# Individualised brain signatures in a FTLD clinical cohort: cognitive relevance and disease progression

**DOI:** 10.64898/2026.12.14.26368977

**Authors:** Kirsten W R Schröder, Enrico Premi, Valeria Bracca, Serena Verdi, Anthi Papouli, Rosa Manenti, Giuliano Binetti, Roberto Gasparotti, Andre F Marquand, James H Cole, Barbara Borroni, Martina Bocchetta

**Affiliations:** Dementia Research Centre, Department of Neurodegenerative Disease, UCL Queen Square Institute of Neurology, University College London, London, United Kingdom; Stroke Unit, ASST Spedali Civili Brescia, Brescia, Italy; Department of Clinical and Experimental Sciences, University of Brescia, Brescia, Italy; UCL Hawkes Institute, Department of Computer Science, University College London, London, United Kingdom; Neuropsychology Unit, IRCCS Istituto Centro San Giovanni di Dio Fatebenefratelli, Brescia, Italy; MAC-Memory Clinic and Molecular Markers Laboratory, IRCCS Istituto Centro San Giovanni di Dio Fatebenefratelli, Brescia, Italy; Neuroradiology Unit, University of Brescia, Brescia, Italy; Donders Institute for Brain, Cognition, and Behaviour, Radboud University, Nijmegen, the Netherlands; Molecular Markers Laboratory, IRCCS Istituto Centro San Giovanni di Dio Fatebenefratelli, Brescia, Italy

**Keywords:** Frontotemporal Lobar Degeneration, Neuroanatomical Normative Modelling, Individual Neuroimaging Biomarkers, MRI

## Abstract

**Background:** Frontotemporal lobar degeneration (FTLD) is a highly heterogeneous neurodegenerative disease, and its variability in pathology and symptoms makes individual diagnosis and prognosis challenging. Most neuroimaging research assumes homogeneity within patient cohorts, but neuroanatomical normative modelling allows for the estimation of individual deviations from the norm, across different brain regions. This study quantifies neuroanatomical dissimilarity patterns in FTLD patients, including longitudinally, and their links with cognition.

**Methods:** Volumetric T1-weighted brain MRIs of 496 participants (89 healthy controls (HC), 149 behavioural variant frontotemporal dementia (bvFTD), 28 semantic variant primary progressive aphasia (svPPA), 114 non-fluent variant primary progressive aphasia (nfvPPA), 59 corticobasal syndrome (CBS), 56 progressive supranuclear palsy (PSP), and one patient with FTD with amyotrophic lateral sclerosis (FTD-ALS)) were processed using FreeSurfer v.6.0.0. Subcortical volumes, cortical thickness and surface area across 187 regions were extracted and used as input for normative modelling (reference dataset of over 43,500 healthy individuals). 70% of HCs were used to adapt the Bayesian linear regression algorithm, accounting for age, sex, and scanner. Regions with a z-score <-1.96 were classified as outliers. 367 patients had Clinical Dementia Rating scale (CDR)^®^+NACC FTLD global scores available, and 63 participants had follow-up scans.

**Results:** bvFTD and PSP patients were the most heterogeneous groups for subcortical regions (median Hamming distance=8, IQR=3), and nfvPPA for cortical regions (median=48, IQR=19). Compared to HCs, all patient groups exhibited significantly greater dissimilarity in cortical (thickness and surface area) and subcortical regions (Tukey post hoc tests, all *p*≤0.03). Severe cases (CDR®+NACC_FTLD Global scores ≥ 1) exhibited more outlier regions than mild cases (CDR®+NACC_FTLD ≤ 0.5) across all FTLD forms. Additionally, bvFTD, CBS, PSP and nfvPPA groups at the severe stage showed significantly higher median Hamming distance than mild cases (*p*≤0.001). Longitudinal analysis (*n*=63) showed that only bvFTD patients (*n*=24) exhibited a significant increase in dissimilarity over time (*p*=0.0006).

**Conclusions:** Heterogeneity varies within and between FTLD subtypes and overall is associated with disease severity, and progression in bvFTD. Neuroanatomical normative modelling can provide insights into an individual’s brain health and progression, highlighting heterogeneity even within diagnostic groups and offering potential for individualised disease monitoring.

## Introduction

Frontotemporal lobar degeneration (FTLD) comprises a group of familial and sporadic neurodegenerative disorders and is a leading cause of early-onset dementia, typically presenting before the age of 65 years. Clinical syndromes include behavioural variant FTD (bvFTD), characterised predominantly by behavioural and personality changes, and primary progressive aphasia (PPA), characterised by language impairment.^1^ The main PPA variants are logopenic (lvPPA), semantic (svPPA) and non-fluent variant (nfvPPA), which results in impaired confrontation naming and impaired single-word comprehension, and agrammatism in language production and/or effortful, halting speech associated with apraxia of speech, respectively.^2^ Additionally, patients can present with overlapping motor symptoms, including amyotrophic lateral sclerosis (ALS), corticobasal syndrome (CBS) and progressive supranuclear palsy (PSP).^3,4^

Heterogeneity is evident not only in the clinical presentation, but also in the underlying pathology, age of onset, rate of progression, and symptom severity.^3,5,6^ FTLD is associated with a range of different pathologies and proteinopaties, such as tau, transactive response DNA binding protein 43 (TDP-43), or FUS-Ewing sarcoma-TAF15 (FET).^7^ Although each pathological variant can target distinct epicentres of neurodegeneration in each patient, substantial neuroanatomical overlap exists.^8^ Consequently, predicting the underlying pathology at the individual level based solely on spatial atrophy patterns remains challenging. Despite the progress made in recent FTLD research, knowledge gaps still exist, especially for sporadic forms.^3^ There is no clear association between the underlying pathology, neuroanatomical patterns, and clinical presentations both across and within FTLD-associated disorders,^4^ with sporadic cases displaying greater variability than familial FTLD forms.^8^ The high heterogeneity and difficulties in predicting disease trajectory hinder precise and personalised diagnosis and prognosis assessments.

Although originally described as a cortical dementia, FTD presents neurodegeneration in subcortical regions too.^9–11^ Neuroimaging, particularly structural magnetic resonance imaging (MRI), is fundamental to detect and measure specific atrophy patterns in brain regions associated with FTLD variants.^3,9–11^ Most research still assumes patient homogeneity by focusing on distinguishing the “average” FTLD patient from the healthy population, which does not reflect the real-world clinical context and the heterogeneity of FTLD.^12–14^

Furthermore, group-level differences and intra-group heterogeneity have not yet been fully quantified and validated in the clinical population, and it remains unclear how much group-level analyses are applicable at the individual patient level.^14,15^ The limited attempts to address these issues to date may lie in the fact that it is challenging to capture and incorporate dementia heterogeneity in study designs.^14,16^

Neuroanatomical normative modelling is an emerging approach that uses MRI-derived brain measures to quantify how each individual deviates from a healthy reference population.^12,16,17^ By integrating age, sex and site as covariates, the model uses the concept of centiles to calculate regional z-scores, reflecting whether someone is above or below the normative distribution per brain region.^14,17,18^ The z-scores can be used for further analyses, such as visualising individual spatial atrophy patterns, assessing correlations with positron emission tomography (PET) measures,^18,19^ non-imaging biomarkers and cognitive assessment,^18–21^ and modelled using longitudinal data to analyse within-patient changes and between-patient heterogeneity over time.^14,18^ Normative modelling can potentially address the issue of heterogeneity in neurological conditions by looking at the individual level, offering patient-centred information on individual deviation patterns, neuroanatomical profiles and overall brain health, which could improve prognosis, trial stratification and disease monitoring, particularly relevant in a clinically heterogenous disorder such as FTLD.^17^

Neuroanatomical normative modelling incorporates both cortical and subcortical regions, facilitating the investigation of how various neurological conditions affect a broad range of brain structures. This approach has previously been applied to other dementias, such as Dementia with Lewy bodies^21^ and Alzheimer’s disease (AD) cohorts.^18–20^ More recently, this approach has been applied to FTLD variants in a research cohort^22^: here we expand the research by investigating the effect of segmentation quality on atrophy patterns in patients seen in clinical settings, exploring neuroanatomical normative modelling using cortical surface area, applying correlations with a wider range of cognitive data, and investigating longitudinal outcomes. We aim to a) capture patient-specific variability and quantify spatial patterns of neuroanatomical heterogeneity; b) assess clinical relevance and correlate with cognitive measures; and c) evaluate (intra-individual) variability over time.

## Material and methods

### Participants

This study utilised a clinical dataset of 496 participants who attended the dementia clinic at the Centre for Neurodegeneration Disorder, University of Brescia (Italy) from 2002 to 2023. This retrospective longitudinal study recruited participants from the University of Brescia and IRCCS Istituto Centro San Giovanni di Dio, Fatebenefratelli, Italy. The cohort has previously been described by Libri and colleagues.^23^ Individuals were classified as cognitively unimpaired healthy controls (HC) (*n*=89), or diagnosed with bvFTD (*n*=149), CBS (*n*=59), nfvPPA (*n*=114), svPPA (*n*=28), PSP (*n*=56), or FTD with ALS (FTD-ALS) (*n*=1) according to clinical criteria.^2,24–29^ Each patient underwent a comprehensive neurological evaluation including brain imaging. In a subset of patients, additional biomarker analysis, including cerebrospinal fluid (CSF) measurements (Aβ1-42, p-tau181, and t-tau), or amyloid PET were performed to exclude AD, and 116 participants underwent follow-up MRI scanning. Written informed consent was obtained from all participants according to the Declaration of Helsinki. The study protocol was approved by the local ethics committee in Brescia (University of Brescia: NP 2189; IRCCS Istituto Centro San Giovanni di Dio, Fatebenefratelli: 42-2019) and UCL Research Ethics Committee (27801/001).

### Disease severity and Cognitive measures

As part of the routine clinical evaluation, patients underwent standardised cognitive assessments, including the Rey-Osterrieth complex figure test (copy and recall),^30^ the Rey’s word list learning test (delayed recall),^31^ and phonemic and semantic verbal fluency tests.^32^ Neuropsychiatric Inventory (NPI)^33^ and Frontal Behavioural Inventory (FBI) (subscale A (FBI-A), subscale B (FBI-B), and total global score (FBI-AB), measuring deficit-type or hypoactive (negative) behaviours (A), hyperactive or disinhibited (positive) behaviours (B), and total (AB) scores respectively)^34^ were used to assess neuropsychiatric and behavioural changes. Disease severity was evaluated by the Clinical Dementia Rating scale (CDR^®^) Staging Instrument plus National Alzheimer’s Coordinating Centre (NACC) for Frontotemporal Lobar Degeneration including Behaviour and Language domains (CDR^®^+NACC_FTLD),^35^ using both global and sum of boxes (SoB) scores. Data were not available for HCs and follow-up visits, and for a subgroup of patients at baseline (number of patients with data missing for: CDR®+NACC_FTLD Global=40, CDR®+NACC_FTLD SoB=71, NPI=42, letter fluency=84, semantic fluency=87; FBI-A and FBI-B=66, FBI-AB=61, Rey’s figure recall=107, Rey’s list delayed recall=307, Rey-Osterrieth figure copy=94).

### MRI acquisition and image processing

Volumetric T1-weighted (Magnetization Prepared Rapid Gradient Echo, MPRAGE) images were acquired from 1.5T (Avanto and Simphony) and 3T MRI (Skyra) Siemens scanners within one month from the cognitive assessment and underwent quality control (QC). QC involved visual inspection of the raw scans for technical and motion artefacts. Each scan was scored and classified into three categories: fail (significant artefacts that significantly affected ability to detect anatomical boundaries), moderate pass (presence of some artefacts but brain structures are still distinguishable), and definite pass (minimal to no artefacts). Additionally, scans were excluded from further analysis if any abnormalities not related to FTLD pathology were detected.

All T1-weighted scans (baseline and all follow-up available scans *n*=651) were processed using the FreeSurfer v6.0.0 cross-sectional recon-all function.^36^ Segmentation outputs were all visually reviewed and were classified into three categories: fail (severe under-, over-, and/or absent segmentation, with segmented boundary significantly misaligned from visible anatomy), moderate pass (under-and/or over-segmentation of one or more regions, with segmented boundary preserving general structure), and definite pass (minimal under-and/or over-segmentation). The subcortical and cortical segmentations were evaluated and scored separately. Thickness and surface area from 150 cortical regions and volumes from 37 subcortical regions were extracted from the Destrieux^37^ and FreeSurfer subcortical aseg atlases,^38^ respectively. Mean cortical thickness was also calculated.

Grey matter (GM), white matter (WM), CSF and total intracranial volume (TIV) were computed with Statistical Parametric Mapping v.12 (SPM12) (Statistical Parametric Mapping, Wellcome Trust Centre for Neuroimaging, London, UK)^39^ running under Matlab R2023b (Math Works, Natick, MA, USA). We used these measures to determine whole-brain volume (grey and white matter) corrected for TIV^40^ and to quantify brain atrophy, as a biological proxy for disease severity, independently from FreeSurfer measures used as input for the normative modelling results.

### Neuroanatomical normative modelling

The subcortical volumes and cortical thickness values from FreeSurfer were used as inputs for a normative model with a reference dataset of 58,836 healthy individuals (age range: 2-100 years old) from 82 sites. For the cortical surface area, we used a healthy reference training dataset of 43,524 individuals (age range: 5-100 years) from 66 sites. On these training datasets, we implemented two non-Gaussian Bayesian linear regression models (one for subcortical volumes and cortical thickness, and one for cortical surface area) to adjust for age, sex and site. We then calibrated the estimated individual z-scores to our specific dataset via an adapted transfer learning approach using an adaptation dataset which consisted of 70% of randomly selected HCs (*n*=62, age range 21.6–82.2 years old, 42 females) from the University of Brescia dataset. The remaining 30% of HCs and all patients, including their follow-up scans, were used as the test dataset, and their individual z-scores for cortical thickness, cortical surface area and subcortical regions were extracted for further analyses. These steps were completed using the PCNtoolkit v0.31, available on the PCN online platform (https://pcnportal.dccn.nl/).^12^ An in-depth description of the model is described by Fraza^41^ and Rutherford.^42^

## Statistical analysis

### Demographic variables

All statistical analyses were conducted using R studio v.4.4.2 and statistical significance was defined as *p*<0.05.

Associations between categorical demographic variables were assessed using chi-square tests. For continuous data, group differences were evaluated using one-way analysis of variance (ANOVA).

### Outlier analyses

Outlier regions were defined as those which had a z-score of <-1.96, which corresponds to the 2.5^th^ percentile of the normative distribution, where lower values indicate a smaller brain region than in HCs. To reflect the same directionality, ventricular values were inverted, so that negative values indicate larger ventricles than the norm.^18^ The number of outlier regions were then summed up to determine the total outlier count (tOC), a metric used in normative modelling applied to dementia cohorts,^18–22^ which reflects the total number of outlier regions of each participant (from 0 to 150 for cortical thickness and surface area; from 0 to 37 for subcortical volumes). Outlier proportions for each region were calculated for all diagnostic groups and mapped onto the Destrieux and FreeSurfer subcortical aseg atlas using the ggseg R package.^43^ Unadjusted linear regression was used to assess group differences in cortical and subcortical z-scores, while negative binomial regression was used for tOC.

After thresholding outliers into a binary variable (outlier=1, non-outlier=0) for each brain region, we calculated the pairwise Hamming distances between individuals. Hamming distance is a quantitative measure of dissimilarity between strings or vectors of data, and in our context serves to reflect differences in spatial patterns of outliers between individuals within a group. The median Hamming distance was used to compare between-group dissimilarity using pairwise comparison (Tukey post hoc) for baseline and follow-up visits independently. FreeSurfer measures of total grey and supra tentorial volumes, TIV, left and right mean cortical thickness were excluded from this analysis, as these measures were already represented within the individual regional measures.

The relationship between tOC and cognitive variables was examined using linear regression adjusted for age, sex and years of education while the relationship between tOC and CDR®+NACC_FTLD, neuropsychiatric and behavioural measures were examined using age-and sex-adjusted linear regression. Additionally, age-and sex-adjusted negative binomial regression was used to evaluate tOC group differences and examine the relationship between tOC and SPM TIV-corrected brain volumes. tOC analyses were also stratified according to disease severity, which was defined as “mild disease” when CDR®+NACC_FTLD Global scores ≤ 0.5, and “severe disease” when CDR®+NACC_FTLD Global scores ≥ 1. The single FTD-ALS patient was removed from individual correlation and regression analyses.

### Longitudinal Analyses

For the longitudinal analyses, we only included available scans that were acquired more than 6 months after the initial baseline visit. As a result, 50 were excluded. For participants that had more than one follow-up scan available, we included the first available scan, unless there was an additional scan with segmentation outputs that was of better quality. Follow-up tOC was calculated on the remaining scans to establish outlier proportions and dissimilarity, including within-subject dissimilarity. Moreover, we calculated the annual rate of tOC change with the following formula:

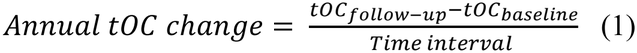

Patients with a tOC difference between baseline and follow-up which was lower than-10 were excluded (*n*=3) from the follow-up analyses, as we attributed this to measurement errors, rather than a true biological volume increase. This left a total of 63 scans in the final longitudinal analyses.

Brain volume was determined and annual percentage whole volume loss was calculated using FreeSurfer brain segmentation volumes as follows:

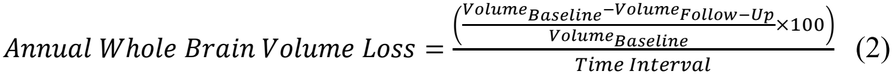

Age-and sex-adjusted linear regression was used to assess the association of annual rate of tOC change with annual whole brain volume change and SPM derived brain volume. We also performed pairwise comparisons (Tukey post hoc) of the median Hamming distance within individuals by comparing vectors between timepoints. For visual representation, outlier proportions were mapped onto the aforementioned atlases.

## Results

### Demographics

The final testing dataset included 434 baseline scans and 63 follow-up scans (Table 1). Across all groups at baseline, there were significant differences in age and cortical QC categories (*p*<0.0001 and 0.03, respectively), but not in sex distribution. One-way ANOVA revealed significant differences among FTLD groups for CDR®+NACC_FTLD Global, CDR®+NACC_FTLD SoB, NPI, semantic and letter fluency, Rey’s figure copy test and FBI (A, B, AB) raw scores (*p*≤0.03). 162 FTLD patients had a CDR®+NACC_FTLD Global score ≤ 0.5 and 205 had a score ≥ 1. At follow-up, age remained statistically significant (*p*=0.0002), whereas sex distribution remained non-significant. Additionally, annual brain volume loss, rate of tOC change, and subcortical QC outcomes were also significant (*p*≤0.006).

**Table 1.** Demographic table of participants of this study. : Demographic and basic brain characteristics of the baseline and follow-up test dataset included in the final analyses. One-way Analysis of Variance (ANOVA) and χ2 were used to assess statistical differences. Reported and analysed neuropsychological scores were raw scores and not normatively corrected.

|  | **HC** | **bvFTD** | **svPPA** | **nfvPPA** | **CBS** | **PSP** | **FTD-ALS** | **Statistical differences** |
|---|---|---|---|---|---|---|---|---|
| **n (baseline)** | 27 | 149 | 28 | 114 | 59 | 56 | 1 | - |
| **Sex (F:M)** | 16:11 | 65:84 | 17:11 | 62:52 | 25:34 | 22:34 | 0:1 | *χ*<sup>2</sup> = 9.55, *p* = 0.14 |
| **Age (years; range)** | 20.0 - 79.7 | 40.6 - 81.7 | 50.3 - 82.4 | 43.2 - 82.0 | 41.0 - 80.2 | 58.2 - 86.6 | 56.4 | - |
| **Age (years; mean ± SD)** | 51.0 ± 15.6 | 66.0 ± 7.9 | 65.1 ± 8.7 | 66.7 ± 8.8 | 64.9 ± 7.9 | 73.1 ± 6.9 | 56.4 ± 0.0 | F (6, 427) = 20, *p* < 0.0001 |
| **QC Cortical (Pass : Fail)** | 19:8 | 93:56 | 16:12 | 75:39 | 51:8 | 39:17 | 1:0 | *χ*<sup>2</sup> =13.67, *p* = 0.03 |
| **QC Subcortical (Pass : Fail)** | 22:5 | 125:24 | 19:9 | 90:24 | 52:7 | 49:7 | 1:0 | *χ*<sup>2</sup> = 7.85, *p* = 0.25 |
| **CDR®+NACC_FTLD Global scores ≤ 0.5: CDR®+NACC_FTLD Global scores ≥1** | - | 45:95 | 8:18 | 29:62 | 43:13 | 37:16 | 0:1 | *χ*<sup>2</sup> =54.78, *p* < 0.0001 |
| **CDR®+NACC_FTLD Global (mean ± SD)** | - | 1.4 ± 0.9 | 1.2 ± 0.7 | 1.3 ± 0.8 | 0.6 ± 0.5 | 0.7 ± 0.5 | 1 ± 0 | F (5, 361) =12.13, *p* < 0.0001 |
| **CDR®+NACC_FTLD SoB (mean ± SD)** | - | 5.8 ± 4.1 | 5.5 ± 3.5 | 5.7 ± 4.1 | 3.3 ± 3.4 | 3.9 ± 3.4 | 5 ± 0 | F (5, 328) =4.13, *p* = 0.001 |
| **NPI (mean ± SD)** | - | 17.1 ± 11.1 | 11.7 ± 7.5 | 10.8 ± 9.5 | 10.5 ± 9.1 | 11.9 ± 10.6 | 10 ± 0 | F (5, 354) = 6.12, *p* < 0.0001 |
| **Fluency Semantic (mean ± SD)** | - | 23.5 ± 11.2 | 14.7 ± 9.7 | 15.8 ± 11.3 | 28.1 ± 11.1 | 23.5 ± 8.8 | 8 ± 0 | F (5, 307) = 11.28, *p* < 0.0001 |
| **Fluency Letter (mean ± SD)** | - | 17.8 ± 11.0 | 17.0± 11.2 | 10.8 ± 9.6 | 20.3 ± 9.5 | 15.3 ± 9.4 | 4 ± 0 | F (5, 311) =6.68, *p* < 0.0001 |
| **Rey’s list delayed recall (mean ± SD)** | - | 4.6 ± 3.7 | 3.7 ± 3.4 | 3.9 ± 3.7 | 5.3 ± 4.1 | 5.9 ± 3.2 | - | F (4, 94) = 0.82, *p* = 0.52 |
| **Rey’s Figure Recall (mean ± SD)** | - | 7.8 ± 6.6 | 6.7 ± 6.2 | 7.0 ± 6.4 | 9.7 ± 6.1 | 8.3 ± 5.6 | 10 ± 0 | F (5, 287) = 1.35, *p* = 0.24 |
| **Rey’s Figure Copy (mean ± SD)** | - | 23.5 ± 9.8 | 27.5 ± 8.5 | 20.0 ± 12.3 | 24.0 ± 9.3 | 21.9 ± 9.1 | 15 ± 0 | F (5, 299) = 2.52, *p* = 0.03 |
| **FBI-A (mean ± SD)** | - | 12.0 ± 7.1 | 10.9 ± 5.3 | 10.6 ± 6.9 | 5.3 ± 5.7 | 5.2 ± 6.1 | 14 ± 0 | F (5, 329) = 12.88, *p* < 0.0001 |
| **FBI-B (mean ± SD)** | - | 6.5 ± 5.7 | 4.8 ± 3.7 | 2.0 ± 2.6 | 1.2 ± 1.9 | 2.5 ± 4.7 | 3 ± 0 | F (5, 329) = 17.3, *p* < 0.0001 |
| **FBI-AB (mean ± SD)** | - | 18.5 ± 11.1 | 15.8 ± 7.9 | 12.6 ± 8.5 | 7.1 ± 7.9 | 7.7 ± 9.8 | 17 ± 0 | F (5, 334) = 15.59, *p* < 0.0001 |
| **Follow-Up** |  |  |  |  |  |  |  |  |
| **n (follow up)** | 8 | 24 | 11 | 7 | 2 | 11 | - | - |
| **Sex (F:M)** | 6:2 | 8:16 | 6:5 | 3:4 | 1:1 | 5:6 |  | *χ*<sup>2</sup> = 4.62, *p* = 0.46 |
| **Age (years; range)** | 41.6 – 77.5 | 51.8 – 83.0 | 52.5 - 72.3 | 57.2 – 73.5 | 70.1 - 81.0 | 60.5 - 80.1 | - | - |
| **Age (years; mean ± SD)** | 54.5 ± 11.8 | 67.5 ± 8.9 | 62.1 ± 6.1 | 64.2 ± 6.5 | 75.5 ± 7.8 | 73.0 ± 7.0 | - | F (5, 57) = 5.80, *p* = 0.0002 |
| **QC Cortical (Pass : Fail)** | 8:0 | 17:7 | 7:4 | 7:0 | 2: 0 | 9:2 | - | *χ*<sup>2</sup> = 7.19, *p* = 0.21 |
| **QC Subcortical (Pass : Fail)** | 6:2 | 17:7 | 3:8 | 6:1 | 2:0 | 11:0 | - | *χ*<sup>2</sup> = 16.46, *p* = 0.006 |
| **Follow up time (months; mean ± SD)** | 2.7 ± 2.2 | 1.6 ± 0.9 | 1.5 ± 1.0 | 1.6 ± 0.7 | 2.0 ± 1.4 | 1.4 ± 0.8 | - | F (5, 57) = 1.45, *p* = 0.222 |
| **Annual Brain volume loss (mean ± SD)** | -0.3 ± 1.2 | 2.6 ± 1.5 | 1.8 ± 1.3 | 3.0 ± 1.7 | 2.8 ± 0.4 | 0.9 ± 2.3 | - | F (5, 57) = 5.23, *p* = 0.0005 |
| **Rate of tOC change (mean ± SD)** | -0.1 ± 3.4 | 11.3 ± 10.9 | 5.6 ± 5.5 | 15.7 ± 4.9 | 5.4 ± 2.3 | 1.7 ± 5.2 | - | F (5, 57) = 5.46, *p* = 0.0004 |

### Effect of segmentation quality on neuroanatomical patterns

To assess the potential influence of segmentation quality on neuroanatomical patterns, we plotted outlier proportions separately for the full dataset and the subset of scans rated as a “QC pass” and “QC fails” onto brain maps (see Supplementary material; Supplementary Fig. 1). Segmentations categorised as “definite pass” and “moderate pass” were grouped together and labelled as “pass”.

Qualitative visual review of the segmentation outputs indicated that participants with more severe neuroanatomical atrophy were more likely to fail QC, especially for cortical regions. Given that those with low-quality segmentations were typically those with greater atrophy at visual inspection, and therefore more likely to exhibit outlier regions. Considering the similarity in neuroanatomical patterns between the full dataset and the “QC pass” subset, all subsequent analyses were conducted including the full dataset to ensure comprehensive representation of disease severity across diagnosis groups.

### Subcortical volume z-scores across and within clinical groups

All patient groups (except for CBS) showed significantly lower z-scores for the total subcortical volumes than HC (mean ± SD:-0.06±1.07) (*p*≤0.02, Tukey post-hoc pairwise comparison; F(5,427)=8.4, *p*<0.0001; Cohen’s d=0.34 to 1.22, 95% CI [-0.07, 1.89]). In particular, PSP showed the lowest values (-1.58±1.49), followed by bvFTD (-1.44±1.33), nfvPPA (-1.32±0.99), and svPPA (-1.26±0.96). The only FTD-ALS patient had a value of-0.01, and CBS values were-0.59±1.92. Moreover, bvFTD, PSP and nfvPPA showed significantly lower subcortical z-scores than CBS (*p*≤0.013).

Adjusted negative binomial regression revealed that all FTLD groups had significantly higher subcortical tOCs than HCs, (β=1.86 to 2.22, SE=0.28 to 0.31, *p*<0.0001). In particular, bvFTD showed the highest tOC (mean ± SD: 7.17±4.93), followed by PSP (6.77±4.72), nfvPPA (6.25±4.46), svPPA (6±4.23), and CBS (5.27±5.45). The patient with FTD-ALS had 4 outlier regions, while HC had a mean tOC of 0.67±1.07 (Fig. 1A).

**Figure 1.**
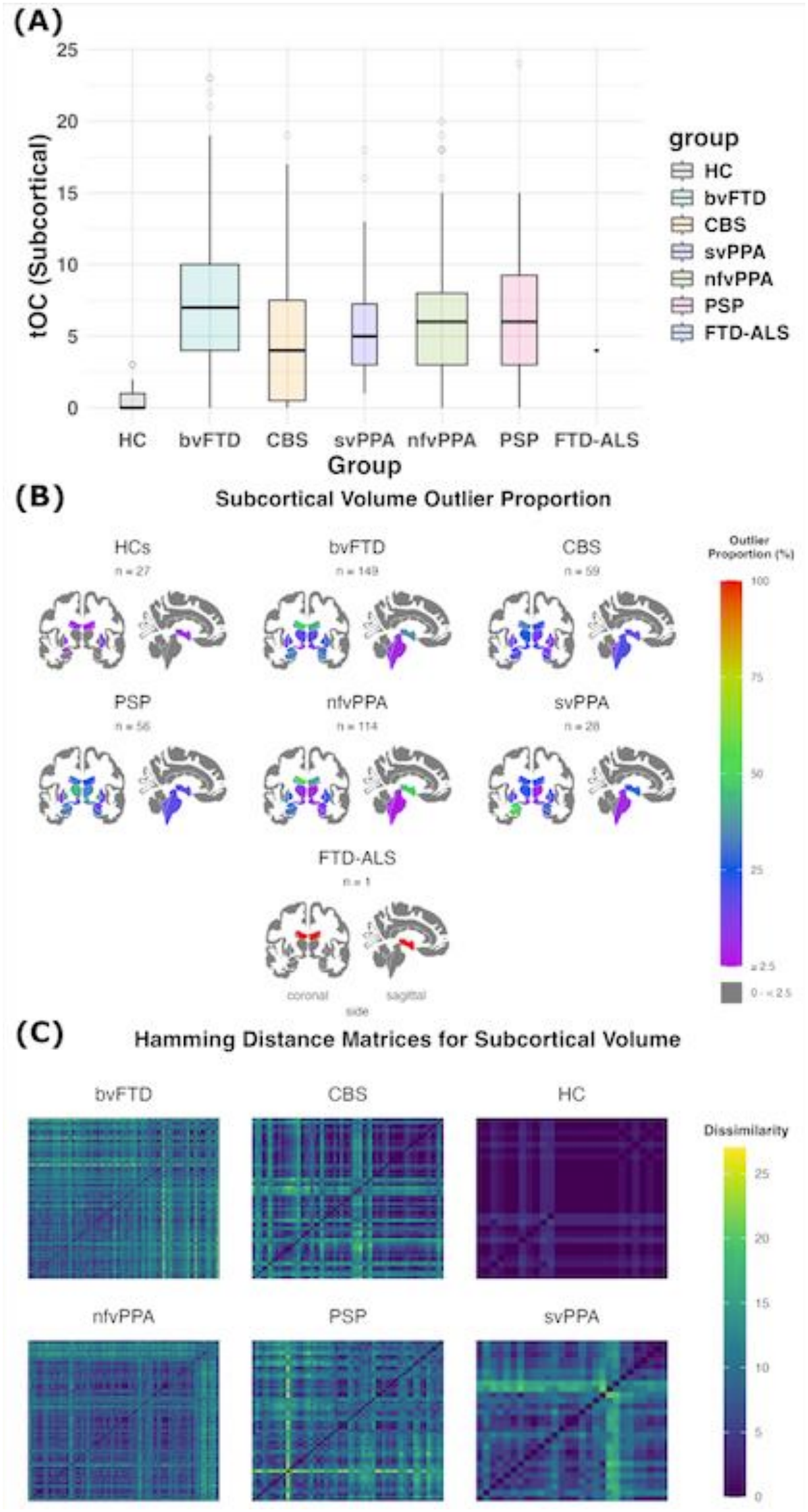
Subcortical total outlier scores, outlier brain maps, and Hamming distance matrices by diagnostic group: **A**) Box plot of the total outlier count (tOC) for subcortical regions in each diagnostic groups. Box width is proportional to the sample size. **B)** Subcortical brain maps showing outlier proportion per region for all patients, with the colour bar representing outlier proportions from 2.5% to 100%, and grey indicating subcortical regions with 0 - < 2.5% outliers. **C**) Hamming distance heatmaps for subcortical volumes for each group. The x-and y**-**axes represent the participants within each group. Darker colours reflect lower Hamming distance values, with dark blue being a Hamming distance of 0, meaning no dissimilarity. Brighter colours reflect a higher Hamming distance value.

When looking at the specific localisation of differences in the subcortical regions, the pattern differed across diagnostic groups (Fig. 1B). The subcortical structures with the highest number of patients who were outliers were the hippocampus for svPPA (left, 57%) and bvFTD (right, 38%), the right pallidum for PSP patients (48%), the left thalamus for CBS (27%), and the left putamen for nfvPPA (39%). Additionally, in the bvFTD, CBS and nfvPPA groups, the left lateral ventricle also showed high number of outliers (52%, 36% and 59% of patients, respectively) indicating enlargement relative to the normative range.

There were significant differences in median Hamming distance for subcortical volumes (one-way ANOVA, F(5, 351)=20.76), *p*<0.0001), with bvFTD (median=8.00, IQR=3.00), PSP (median=8.00, IQR=3.00), nfvPPA (median=7.00, IQR=2.50), svPPA (median=6.00, IQR=3.60), and CBS (median=5.00, IQR=4.00) having significantly greater dissimilarity compared to HCs (*p*<0.0001) ( Figure 1C). Moreover, median Hamming distance for nfvPPA was significantly lower than bvFTD (*p*≤0.035) and PSP, and CBS was significantly lower than bvFTD and PSP (*p*≤0.0005).

### Cortical thickness z-scores across and within clinical groups

There was an overall significant difference in mean cortical thickness z-score for all groups (F(5, 427)=9.68, *p*<0.0001). When compared to HCs (-0.08±1.23), only nfvPPA (-2.38±1.75), bvFTD (-2.20±2.19) and svPPA (-2.02±2.04) showed significantly smaller z-scores (*p*≤0.004, Tukey post-hoc pairwise comparison; Cohen’s d=0.72 to 1.52, 95% CI [0.36, 1.93]), although also PSP and CBS had negative values (-1.23±1.88 and-1.23±1.75, respectively), together with the FTD-ALS patient (-2.22). Moreover, bvFTD had significantly smaller cortical thickness z-scores than CBS and PSP (*p*≤0.025), and nfvPPA than CBS and PSP (*p*≤0.005).

Adjusted negative binomial regression indicated that FTLD groups had a significantly higher tOC for cortical thickness than HCs (β=1.59 to 2.14, SE=0.24 to 0.37, *p*<0.0001). In particular, nfvPPA (46.45±32) had the highest tOC followed by bvFTD (44.4±39.61), svPPA (40.57±35.11), PSP (32.23±38) and CBS (26.83±33.60). The FTD-ALS patient had 40 outlier regions, while HCs had a tOC mean of 5.48±10.54 (Fig. 2A).

**Figure 2.**
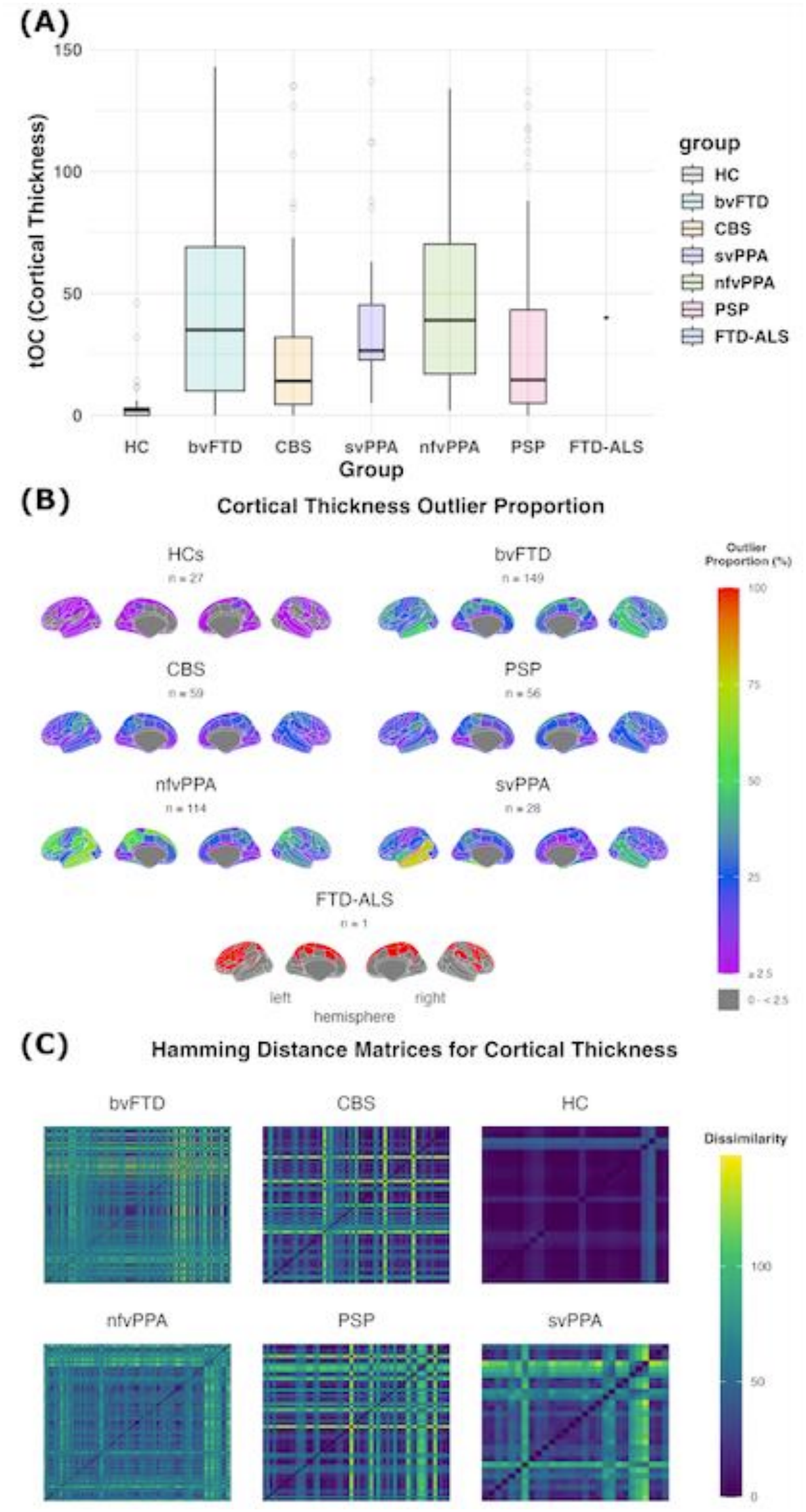
Cortical thickness total outlier scores, outlier brain maps, and Hamming distance matrices by diagnostic group: **A)** Box plot of the total outlier count (tOC) for cortical thickness in each diagnostic groups. Box width is proportional to the sample size. **B)** Cortical brain maps showing outlier proportion per region for all patients, with the colour bar representing outlier proportions from 2.5% to 100%, and grey indicating cortical thickness regions with 0 - < 2.5% outliers. **C)** Hamming distance heatmaps for cortical thickness for each group. The x-and y-axes represent the participants within each group. Darker colours reflect lower Hamming distance values, with dark blue being a Hamming distance of 0, meaning no dissimilarity. Brighter colours reflect a higher Hamming distance value.

Outlier patterns also differed across groups for cortical thickness: the regions with the highest number of patients who were outliers were the left inferior temporal gyrus for bvFTD (52%) and nfvPPA (68%) patients, the right superior parietal gyrus for CBS (44%) and PSP (46%), and the left superior lateral temporal gyrus for svPPA (89%) (Figure 2B).

Greater dissimilarity was found in patient groups compared to HCs (Fig. 2C) (one-way ANOVA, F(5, 427)=30.33, *p*<0.0001), as the median Hamming distance was significantly higher in all patient groups when compared to HCs (*p*<0.0001, pairwise post hoc analysis). Additionally, bvFTD (median=46.00, IQR=29.00) also had significantly higher Hamming distances than CBS (median=25.00, IQR=18.50), PSP (median=24.75, IQR=26.75) (*p*≤0.001), and svPPA (median=28.00, IQR=20.12; *p*<0.05), while nfvPPA (median=47.50, IQR=18.75) had a significantly higher median Hamming distance than CBS and PSP (*p*≤0.0004).

### Cortical surface area across and within clinical groups

FTLD patients overall had a significantly higher tOC of cortical surface area compared to controls (β=0.91 to 1.12, SE=0.22 to 0.27, *p*≤0.0005). Mean surface area tOC for the FTLD groups were 13.08±12.02 for bvFTD patients, 11.17±11.82 for CBS, 11.07±7.75 for svPPA, 10.43±10.42 for nfvPPA, 10.05±9.88 for PSP, and the FTD-ALS patient showed 9 outlier regions.

When looking at the pattern of outliers, this was more homogenous for cortical surface area values than for cortical thickness across groups, with a lower number of outliers across regions and groups overall. Regions with the highest number of patients who were outliers included the left superior occipital and transverse sulcus for both PSP and CBS (29%), the left inferior temporal gyrus for nfvPPA (28%) and left orbital sulci for bvFTD (23%). Notably, 50% of svPPA patients had outlier values in the left inferior temporal sulcus (Fig. 3A).

**Figure 3.**
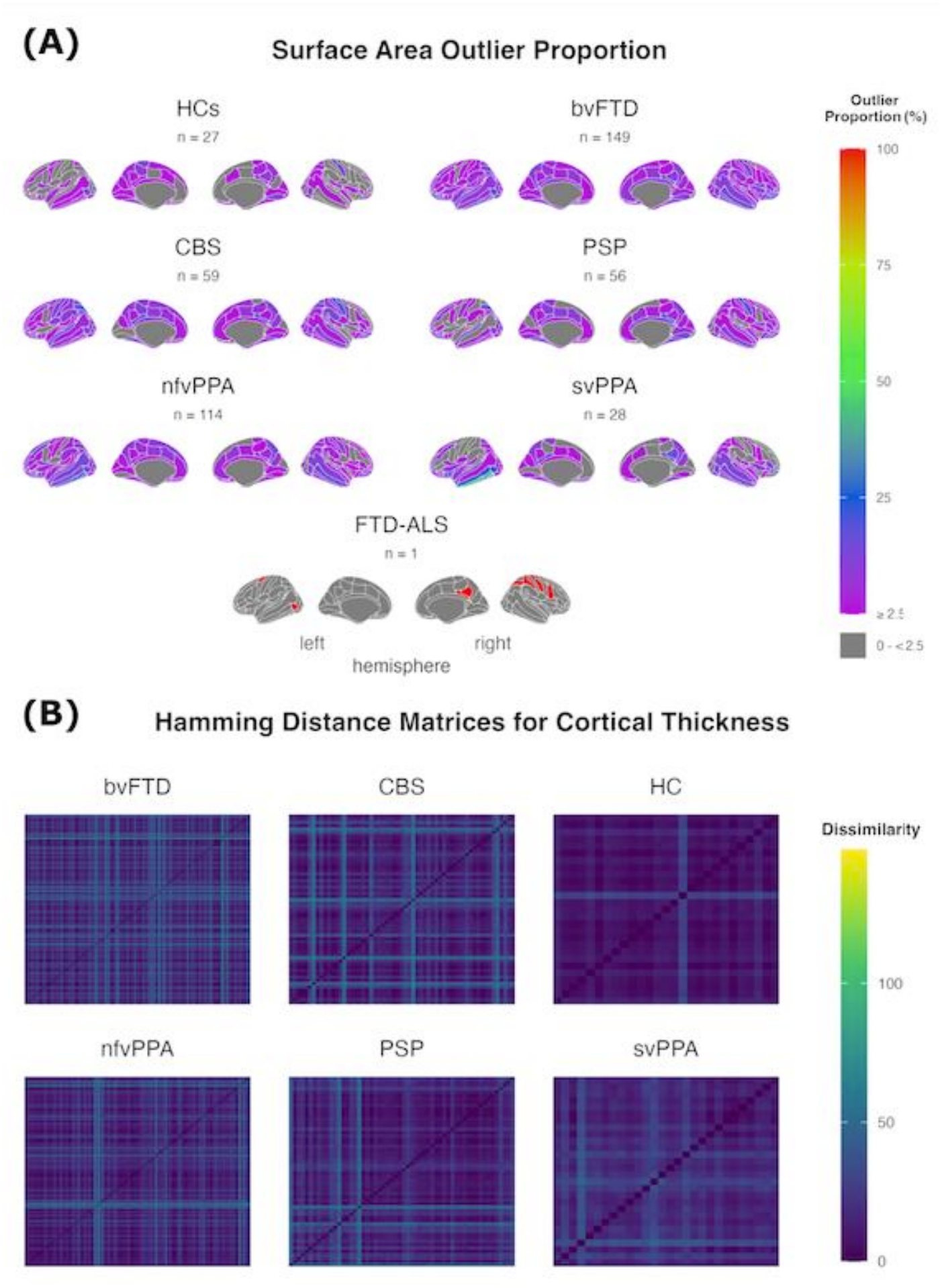
Cortical surface area outlier brain maps, and Hamming distance matrices by diagnostic group: **A)** Cortical brain map showing outlier proportion per region for all patients, with the colour bar representing outlier proportions from 2.5% to 100%, and grey indicating cortical surface area regions with 0 - < 2.5% outliers. **B)** Hamming distance heatmaps for cortical surface area for each group. The x-and y-axes represent the participants within each group. Darker colours reflect lower Hamming distance values, with dark blue being a Hamming distance of 0, meaning no dissimilarity. Brighter colours reflect a higher Hamming distance value.

Although the Hamming distance displayed less within-group dissimilarity (Fig. 3B) compared to cortical thickness, the overall difference between groups was significant (one-way ANOVA, F(5, 427)=8.70, *p*<0.0001). Pairwise comparisons revealed that the median surface area Hamming distance of bvFTD (median=17.00, IQR=12.00), nfvPPA (median=13.25, IQR=9.38), PSP (median=12.50, IQR=10.38), svPPA (median=16.25, IQR=6.25) and CBS (median=14.00, IQR=11.00) groups was significantly higher compared to HCs (median=8.00, IQR=4.00; *p*≤0.03). Furthermore, bvFTD also had a significantly higher Hamming distance than nfvPPA (*p*=0.003) and PSP (*p*=0.01).

### Evaluating clinical relevance

Adjusted linear regression revealed no significant association between tOC and NPI, FBI-B and Rey’s list delayed recall when considering the whole patient cohort. However, when looking at the diagnostic groups separately, there were significant correlations between tOC and specific clinical measures (Supplementary Table 2). In bvFTD, tOC was positively associated with FBI (A and AB, β=0.05, *p*≤0.03) and negatively associated with semantic and letter fluency (β=-0.08; 0.09, *p*≤0.0009), as well as Rey’s figure copy and recall (β=-0.05; 0.06, *p*≤0.003). nfvPPA showed significant negative associations with letter fluency and Rey’s figure copy (β=-0.12;-0.13, *p*≤0.0004), and significant positive correlations with FBI (A and AB, β=0.08;0.09, *p*≤0.0006). For CBS, tOC was negatively associated with semantic and letter fluency (β=-0.19;-0.1, p≤0.007), and Rey’s figure recall and copy (β=-0.10;-0.20, *p*≤0.0001). Similarly, in PSP, tOC was negatively associated with semantic fluency (β=-0.07, *p*=0.03), and Rey’s figure recall and copy (β=-0.05;-0.08, *p*≤0.015). No other significant associations were identified.

### Disease Severity

#### Brain volumes as biological proxy

Age-and sex-adjusted negative binomial regression showed a significant negative association between brain volumes independently measured with SPM (and corrected for TIV) and tOC across the cohort (β=-9.48, SE=0.75, *p*<0.0001, Supplementary Fig. 2).

#### CDR®+NACC_FTLD Sum of Boxes (SoB)

Age-and sex-adjusted linear regression showed a significant positive relationship between tOC and CDR®+NACC_FTLD SoB scores for all groups (β≤0.07; *p*≤0.001), except for svPPA (Fig. 4A). Adjusted linear regression between the CDR®+NACC_FTLD SoB scores and SPM whole-brain volume showed that these were negatively associated, but this association was only significant for bvFTD (β=-24.08; *p<*0.0001), CBS (β=-28.38; *p*=0.003), and nfvPPA (β=-34.13; *p* <0.0001) (Fig. 4B).

**Figure 4.**
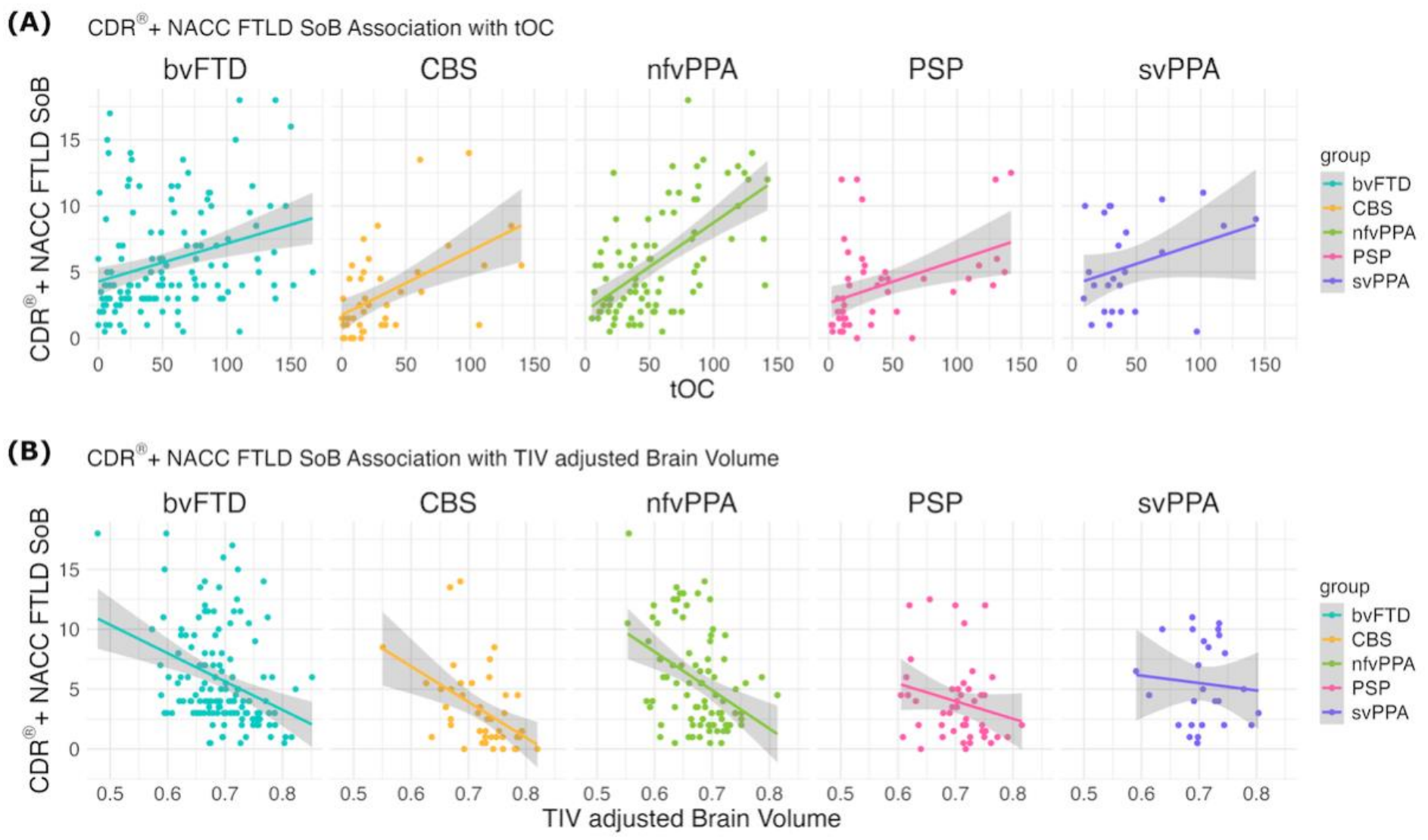
**CDR®+NACC_FTLD SoB scores associations**: Associations between CDR®+NACC_FTLD SoB scores and **A)** total outlier count (tOC) and **B)** brain volume derived from SPM (and adjusted for TIV) in each diagnostic group from the linear regression model.

#### CDR®+NACC_FTLD Global scores for disease severity

Outlier proportions varied across disease severity categories within each diagnosis group (Fig. 5A, B; Supplementary Table 3). In all diagnostic groups, the severe disease stages showed a higher number of outlier proportions across brain regions compared to the mild stages (CBS: 171 regions; PSP: 164; nfvPPA: 158; bvFTD: 152), while a small number of regions showed the same (*n*=5-8) or lower (*n*=3-25) outlier proportions across stages. Compared to other FTLD variants, svPPA, although still showing overall more regions with higher proportions at severe disease than at mild stage (*n*=110), had 65 regions with lower proportions of outliers at the severe than at the mild stage.

**Figure 5.**
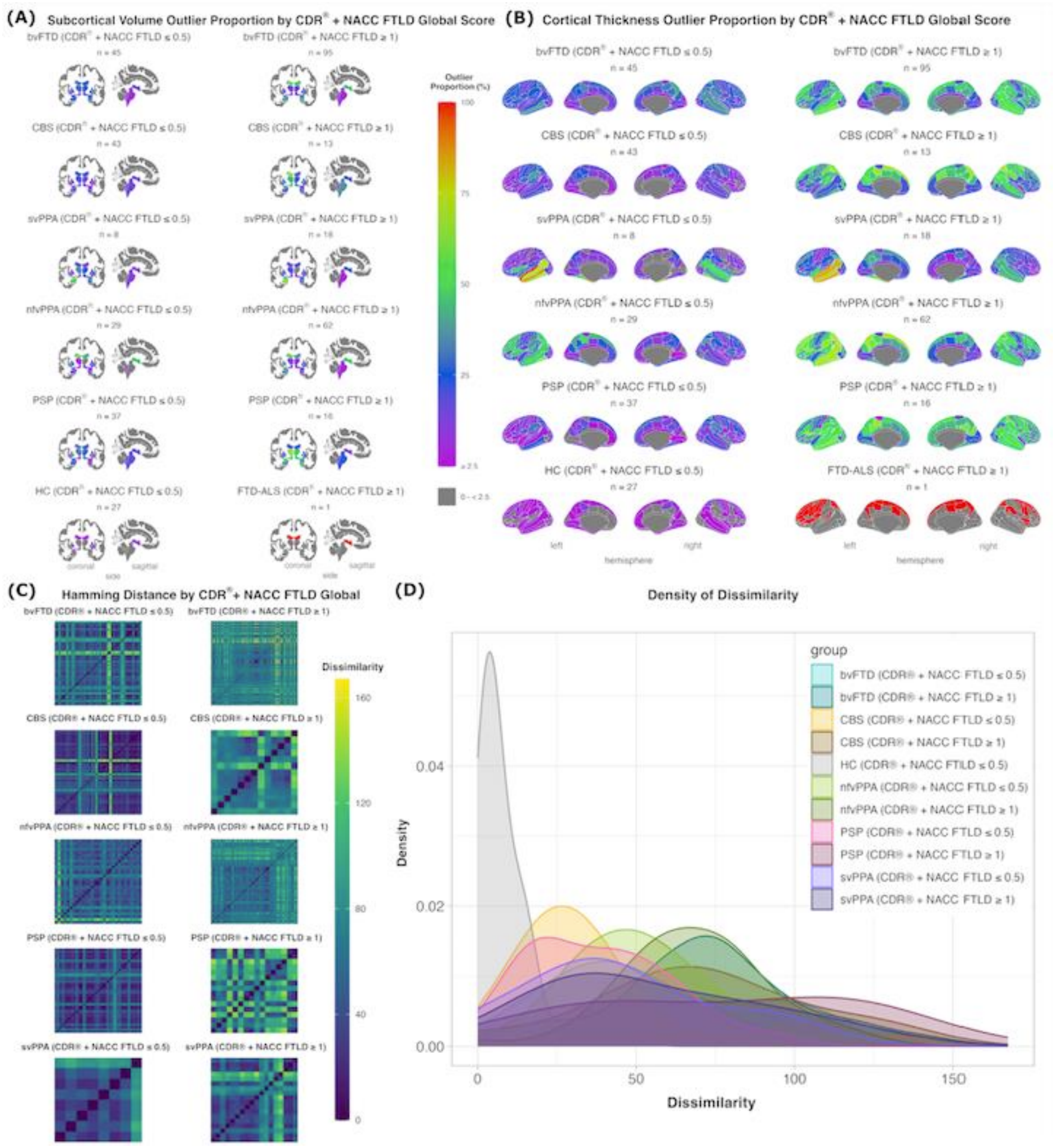
Outlier brain maps, Hamming distance matrices and density stratified by CDR^®^+ NACC FTLD Global score: Outlier proportions, stratified by CDR®+NACC_FTLD Global score (mild cases defined as CDR®+NACC_FTLD Global ≤ 0.5 and severe as CDR®+NACC_FTLD Global ≥ 1), are shown across clinical groups and spatially mapped onto **A)** subcortical maps illustrating subcortical volumes and **B)** cortical brain maps representing cortical thickness regions. The colour bar represents outlier proportions from 2.5% to 100%, and grey indicates regions with 0 - < 2.5% outliers. **C)** Hamming distance heatmaps for each group by CDR^®^**+** NACC FTLD Global severity, where the x-and y-axes represent the participants within each group. Darker colours reflect lower Hamming distance values, with dark blue being a Hamming distance of 0, meaning no dissimilarity. Brighter colours reflect a higher Hamming distance value. **D)** Hamming distance density that reflecting the distribution of outlier dissimilarity within groups and stratified by disease severity, with lighter shades for CDR®+NACC_FTLD Global ≤ 0.5 and darker shades for CDR®+NACC_FTLD Global ≥ 1.

Overall, patients at a severe disease stage had a higher number of outlier regions than patients at a mild disease stage (Supplementary Table 3). Across severity levels, the left lateral ventricle consistently had the most outliers for CBS (mild=26%; severe=69%) and nfvPPA (mild=62%; severe=60%) (Fig. 5A). Among cortical regions, PPA variants showed consistency in regions most affected (Fig. 5B): the left inferior temporal gyrus in nfvPPA (mild=66%; severe=73%), and the left superior lateral temporal gyrus in svPPA (mild=100%; severe=89%).

For mild cases, all FTLD groups had significantly higher median Hamming distance (Supplementary Table 3) than HCs (median Hamming distance=5.00; IQR=3.00; *p*≤0.0007). Additionally, PSP exhibited a significantly lower distance than nfvPPA (*p*=0.02) and bvFTD (*p*=0.0008), and CBS significantly lower than nfvPPA (*p*=0.03). Among severe cases, svPPA had a significantly lower Hamming distance than all other FTLD groups (*p*≤0.006). Pairwise comparisons between stages within each diagnostic group revealed that mild cases had a significantly lower median Hamming distance than severe cases in all diagnoses (except svPPA) (*p*≤0.001), indicating more homogeneity in the milder stage (Fig. 5C, D).

#### Dissimilarity at Baseline and Follow-Up

Overall, the number of outlier regions increased by 12.8 on average across all FTLD groups from baseline to follow-up. tOC for bvFTD increased from 31.2 (±24.3) to 47.1 (±30.5), nfvPPA from 41.3 (±33.6) to 65.3 (±33.6), CBS from 57.5 (±70.0) to 70.0 (±82.0), svPPA from 32.6 (±14.8) to 41.5 (±18.3), and PSP from 22.2 (±21.3) to 25.2 (±22.0). At follow-up, patients showed a significantly higher median Hamming distance (Supplementary Table 4; Supplementary Fig. 3) compared to HCs (*p*≤0.0004). Additionally, bvFTD was significantly more dissimilar than both PSP and svPPA (*p*<0.0001), nfvPPA was more dissimilar than svPPA (*p*=0.03), and PSP and nfvPPA remained significantly dissimilar (*p*=0.004).

Pairwise comparisons for each FTLD variant between baseline and follow-up (Fig. 6A, B) showed that only bvFTD exhibited a significant increase in median Hamming distance from 41.80 (IQR=16.50) at baseline to 58.50 (IQR=16.80) at follow-up (*p*=0.0006). When comparing the bvFTD outlier proportions at both timepoints, we found consistent spatial patterns (Fig. 6D and E). The right superior insula remained the most affected cortical region with 54% bvFTD patients being outliers at both timepoints. Other regions also showed an increase in number of bvFTD patients showing outliers, all 54% at follow-up: these were the right subparietal and right superior temporal sulcus (25% and 38% at baseline, respectively), left lateral ventricle (50%), right amygdala (42%) and left hippocampus (29%). Overall, bvFTD exhibited 139 outlier regions with an increase in patients affected over time, while 38 regions remained stable. Other FTLD groups showed the same pattern and overall numbers of outliers across timepoints, with an overall small increment in outlier proportion over time. However, most regions had stable outlier proportions, with the exception of nfvPPA, as shown in the outlier maps and proportions in Supplementary Table 4 and Supplementary Fig. 3.

**Figure 6.**
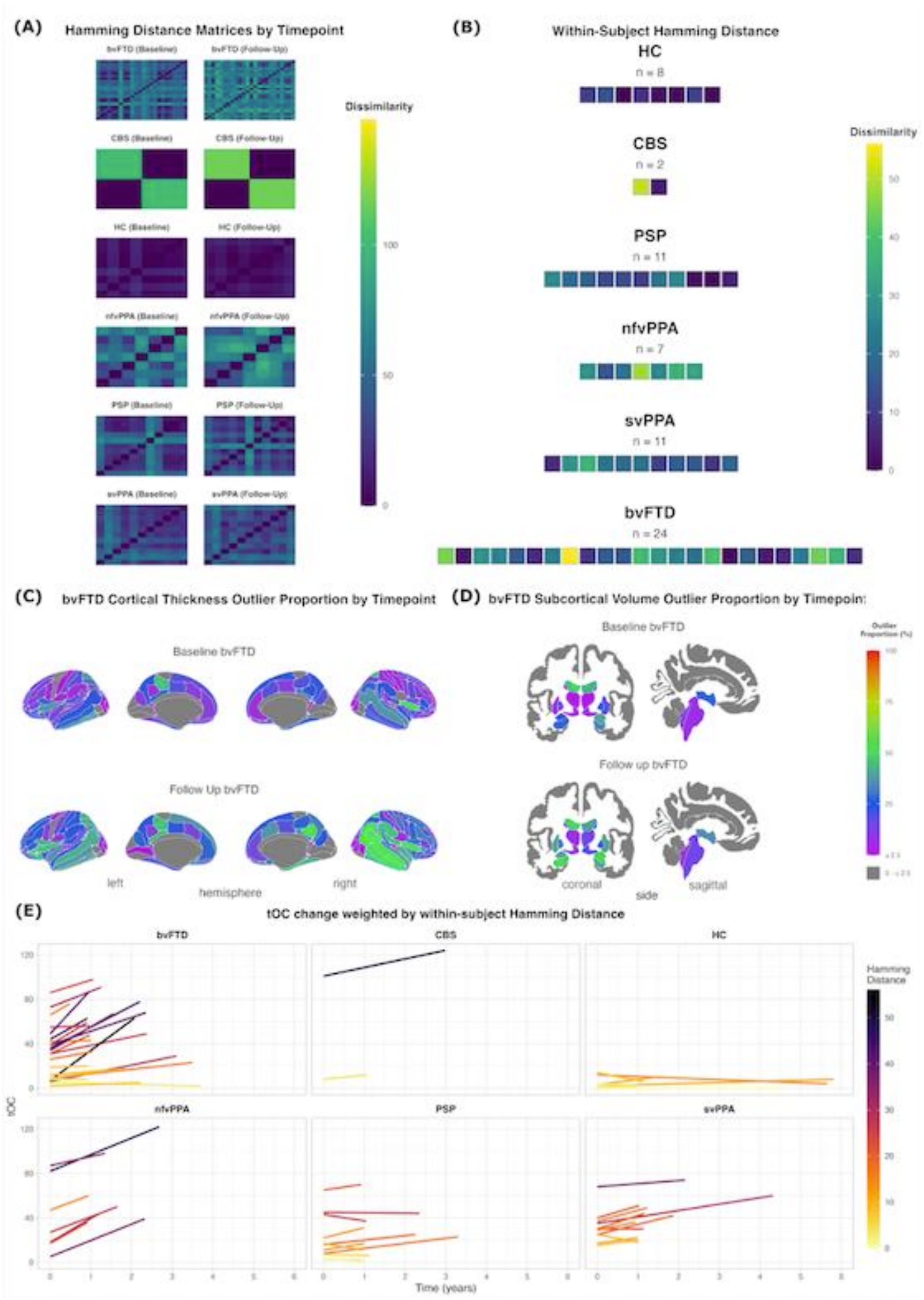
Analyses of longitudinal data: **A)** Hamming distance heatmaps for each group, stratified by baseline (left) and follow-up (right) visits, where the x-and y-axes represent the participants within each group. Darker colours reflect lower Hamming distance values, with dark blue being a Hamming distance of 0, meaning no dissimilarity. Brighter colours reflect a higher Hamming distance value. **B)** Hamming distance heat strips for each group, reflecting the degree of dissimilarity between each individual’s baseline and follow-up outlier patterns. **C)** Cortical brain maps with the outlier proportion per region at baseline (top) and at follow-up (bottom) for bvFTD patients (*n*=24), with the colour bar representing proportions from 2.5% to 100%, and grey indicating regions with 0 - <2.5% outliers. **D)** Subcortical brain maps with the outlier proportion per region at baseline (top) and at follow-up (bottom) for the bvFTD group. **E)** Change in tOC over time, weighted by within-subject Hamming distance.

Within-patient Hamming distance indicates that individuals within the same diagnostic group progress differently over time, as each participant’s outlier pattern between baseline and follow-up visit was compared (Fig. 6B, C). For example, in the bvFTD group (*n*=24), within-subject Hamming distance ranged from 1 to 56, indicating varying degrees of dissimilarity relative to an individual’s baseline profile. nfvPPA had the highest mean rate of tOC change (Table 1), with a mean rate of 15.7±4.9. Furthermore, in Fig. 6C, nfvPPA patient trajectories were associated with higher within-subject Hamming distance, as indicated by the warmer/darker colours. Lastly, age-and sex-adjusted linear regression analysis of SPM TIV-corrected brain volume at baseline and the rate of annual tOC change revealed that there was no statistically significant association in any diagnostic groups, with only the bvFTD group approaching significance (*p*=0.052). However, a significant association was found between rate of tOC change and annual brain volume loss for PSP (*p*=0.02) using adjusted linear regression.

## Discussion

In this study, we applied neuroanatomical normative modelling to a clinical FTLD cohort using subcortical volumes, cortical thickness and cortical surface measures to characterise outlier patterns across subtypes, determine associations between tOC and clinical measures, and investigate progression over time. Overall, bvFTD was the most heterogenous group across all measures, except for nfvPPA for cortical thickness. This aligns with previous studies highlighting that bvFTD exhibits very heterogenous patterns of neurodegeneration compared to other FTLD subtypes,^4^ including normative modelling studies.^22^ Notably, HCs also exhibited outlier regions, consistent with previous normative modelling findings,^18,20^ demonstrating inter-individual variability within healthy populations. This highlights an intrinsic limitation of group-comparison statistical analyses (disease group vs. a limited control sample) compared to normative modelling approaches. Stratifying groups by CDR®+NACC_FTLD Global scores demonstrated that across groups, except for svPPA, patients at a more advanced disease stage had a higher tOC and were significantly more heterogeneous than mild cases. svPPA did not show such difference, probably due to the disease usually being diagnosed late when atrophy is already noticeable^22,44^ and current clinical measures are not reliable to accurately detect early changes or progression.^45^ We also demonstrate that individuals within each disease group progress differently, potentially contributing to greater dissimilarity observed in advanced disease stages.

bvFTD is associated with frontotemporal atrophy, typically localised in the right hemisphere.^15^ Our results showed that the right temporal lobe is the most affected, accompanied by widespread involvement of subcortical structures and the left hemisphere. Additionally, bvFTD was the only group with significant associations between tOC and all behavioural, language and cognitive measures, indicating a strong relation between worsening of symptoms and brain volume loss in this group. Previous studies have reported patients with mild disease severity have bilateral atrophy in the frontal lobe, anterior insula and hippocampus, with greater right hemisphere involvement, whereas patients with higher disease severity exhibited more extensive atrophy in these regions, particularly the frontal lobe, with spreading to posterior regions including the temporal lobes.^46,47^ Our longitudinal results are more consistent with these patterns than when patients at different disease stages are compared, as this latter approach may introduce possible bias due to its cross-sectional nature. However, bvFTD patients displayed increasing within-group dissimilarity using comparisons across disease stages and longitudinally, which may be due to variability in underlying pathology and clinical profiles.^48–50^

The left putamen, inferior frontal lobe and insula are regions involved in motor speech production and are affected in nfvPPA.^10,51^ Our results confirm the left putamen as the most affected subcortical structure in this group, while the left temporal lobe showed greatest cortical involvement.^52^ Stratifying nfvPPA patients by CDR®+NACC_FTLD scores demonstrated high cortical outlier proportions in the left hemisphere in patients at a mild disease severity stage, with severe cases showing further increase in outlier proportions in left cortical regions, alongside similar atrophy patterns emerging in the right hemisphere. Left subcortical structures were consistently affected across disease severity, with higher outlier proportions observed in severe cases. Letter fluency was significantly correlated with tOC, and this association is expected in nfvPPA, as this is one of the typical language impairments seen in this form,^2^ as well as FBI-AB. However, tOC showed significant associations with Rey’s Figure copy and FBI-A measures. This could be driven by the fact that the majority of nfvPPA patients with CDR®+NACC_FTLD data available were severe cases (*n*=62 out of 91). It is known that behavioural changes and executive dysfunctions are features of later disease stages when atrophy has spread to the frontal regions that regulate such functions.^53–58^

svPPA patients displayed outliers predominantly localised in the left temporal lobe, amygdala and hippocampus. This pattern is consistent with previous normative modelling findings^22^ and the expected neuroimaging patterns indicating the inferomedial temporal poles as the disease epicenter,^8,59,60^ usually affecting the language dominant left hemisphere.^4^ Notably, despite cortical surface area measures being less sensitive to neurodegeneration, 50% of individuals deviated from the norm in the left inferior temporal sulcus, further indicating the severity of involvement of this region. svPPA showed moderate dissimilarity across brain measures and this did not change across disease severity or longitudinally as much as for other FTLD forms. We found that more severely affected svPPA individuals presented atrophy spreading into left frontal lobe regions in line with previous literature, with indication that the atrophy pattern was mirrored in the right temporal lobe, although not clearly worsening longitudinally.^15^

CBS and PSP displayed widespread outlier patterns and some overlapping findings. For example, in both groups the right superior parietal gyrus, left superior occipital and transverse sulcus were the most affected regions for cortical thickness and surface areas measures, respectively. CBS had the lowest intra-group heterogeneity for cortical surface area and subcortical measures, and the second lowest for cortical thickness, indicating that it is one of the most homogenous groups across measures. In contrast, PSP had the lowest within-group heterogeneity for cortical thickness but was the most heterogenous for subcortical regions, alongside bvFTD, and showed a moderate median Hamming distance for cortical surface area. In a previous normative modelling study, PSP also had the highest within-group dissimilarity for subcortical regions and lowest for cortical thickness, confirming more subcortical than cortical atrophy in Richardson’s syndrome PSP.^22,61^

In our results, tOC for CBS patients was significantly associated with language (letter and semantic fluency) and cognitive impairments (Rey’s figure recall and copy) but not behavioural measures.^62–64^ Similarly, PSP is also typically associated with behavioural^65^ and cognitive impairment,^66^ but we observed significant cognitive associations only between tOC and semantic fluency, as well as Rey’s Figure recall and copy, with no significant association for phonemic fluency. CDR®+NACC_FTLD stratification showed that CBS displayed widespread cortical involvement in both mild and severe stages, with higher outlier proportions in severe cases and greater subcortical involvement in the left hemisphere compared to milder cases. Severe PSP cases exhibited higher outlier proportions across subcortical and cortical regions bilaterally compared to milder cases, indicating more widespread changes across disease stages than those observed in CBS.

We explored the effect of segmentation quality on normative modelling results and found that cases with severe atrophy were more likely to have poor segmentation, primarily oversegmentation of cortical regions, as observed in svPPA cases. This corresponds with findings from other studies investigating FreeSurfer robustness and segmentation quality. Visual QC inspections revealed cortical thickness measured with FreeSurfer to have higher failure rates in an FTD cohort, where errors were common in frontal regions typically presenting advanced degree of atrophy in v7.4.1,^67^ and in the temporal pole in v5.3 and v6.0.^68^

Here we note that svPPA cases exhibited the highest overall failure rate for FreeSurfer cortical thickness and tissue segmentation, mainly due to over-estimation of the temporal lobe.^68^ Despite the high importance of performing QC, we demonstrated that we were still able to correctly detect outliers in regions at high risk of being over-segmented, as the level of atrophy was so severe that the over-segmentation error did not obscure the loss of tissue.

We also investigated cortical surface area using neuroanatomical normative modelling for the first time in FTLD, as a macroscale proxy for total cortical column count and tangential tension, providing complementary structural dimension to radial cortical thinning, especially in neurodegenerative conditions such as FTLD.^69^ Our results revealed more widespread and more homogenous outlier profiles compared to cortical thickness across groups, suggesting cortical surface area is less sensitive to neurodegeneration than cortical thickness in this population. This finding is consistent with previous studies comparing cortical thickness and surface area in various neurodegenerative diseases.^70,71^ Reduction in cortical thickness is due to brain atrophy which can also affect cortical curvature and geometry, described as “cortical stretching”,^72^ potentially preserving surface area.^70^ Additionally, surface area in most regions is correlated with head and brain size, making surface area less specific and analyses less clear for this disease.^70,73,74^

Overall, the findings confirm that the variability observed in the clinical presentation of patients is also reflected in the heterogeneity of underlying brain changes, particularly for bvFTD. This variability appears to increase with disease severity and worsening of symptoms. The use of tOC in combination with cognitive measures and other biomarkers may be potentially valuable in bvFTD, especially during the early stages of the disease. Such an approach could provide important prognostic information in clinical settings and serve as a potential useful outcome measure in clinical trials.

One of the limitations of this study is the absence of underlying pathology and biofluid biomarkers, such as neurofilament light chains and CSF markers. Similarly, the lack of cognitive and clinical data at follow-up hinders this study from investigating the relationship between brain signatures over time and the clinical progression. Furthermore, more follow-up visits in a larger cohort could investigate whether the tOC rate remains stable over time. Future research including data on specific proteinopathies is needed to further help understand heterogeneity within-groups.^22^

The sample size for some groups, such as FTD-ALS and the subset of follow-up patients, limits some of the statistical power of our analyses. We found significant longitudinal differences in tOC only in bvFTD (*n*=24). Other variants had much smaller sample size, which may have limited our ability to detect significant changes. Future research should explore FTD-ALS and longitudinal progression in larger sample sizes to better characterise the clinical progression in these FTLD cases. Additionally, the potential risk of error should be considered when interpreting the results, as no correction for multiple comparisons was performed.

Detailed specific language measures were not available in the present dataset. Future studies could include measures of naming, single-word comprehension, repetition, grammatical processing and/or motor speech to provide a more fine-grained characterization of brain-language relationships within the PPA subgroups.

Another limitation is that the data is from a single location (Brescia, Italy). Future studies could include a more diverse cohort of patients, which explores the impact of influences such as linguistic and ethnoracial factors, as these could affect executive function, outlier patterns and their correlations.^3,22^ Limitations also exist within the normative model itself, which is trained on cross-sectional data. Di Biase and colleagues^75^ found that normative models trained on cross-sectional data underestimate longitudinal age-related brain changes across regions, especially for non-median centiles, compared to models trained on longitudinal data, thus indicating within-individual brain changes may be underestimated, especially for heterogenous dementia variants. Future research could include a longitudinal normative model to see how individuals change centiles with respect to age-and sex-matched HCs such as using the “z-diff score” metric.^76^ Additionally, future research could use functional and diffusion MRI normative modelling to explore connectivity and microstructural spatial patterns, and further explore their relationship with structural MRI findings and clinical variables.

## Conclusion

Our study applied neuroanatomical normative modelling across three complementary brain measures to characterise individual-specific brain patterns across clinical FTLD subtypes and stages of disease severity. Our findings reveal distinct outlier patterns and within-group heterogeneity, observed both cross-sectionally and longitudinally. Furthermore, neuroanatomical normative modelling shows promise as a tool for monitoring disease progression at the individual level, enabling a more precise understanding of FTLD beyond traditional group-average analyses. By integrating these individual tOC measures with other biomarkers, future studies may improve diagnostic and prognostic accuracy in clinical settings.

## Data availability

Anonymized data may be shared upon reasonable request from a qualified academic investigator for the purpose of replication of procedures and results detailed in this article.

## Acknowledgements

We thank the research participants and their families for their contribution to the study.

