## Supplementary Material for "Individualised brain signatures in a FTLD clinical cohort: cognitive relevance and disease progression"

**Extended analyses on the effect of segmentation quality on neuroanatomical patterns**

For the cortical regions (Supplementary Fig. 1A, B), the right parietal superior gyrus showed some of the highest outlier proportions in PSP (all=46%; QC pass=41%), CBS patients (all=44%; QC pass=39%) and bvFTD (all=51%; QC pass=43%). Additionally, 39% of CBS patients whose scans passed QC also showed outliers in both the left inferior parietal supramarginal and postcentral gyri (all=42% and 39%, respectively). Moreover, when looking at the full bvFTD cohort, 52% of patients showed outliers in the left inferior and middle temporal gyrus (QC pass=38% and 41%, respectively). The left inferior temporal gyrus (all=68%; QC pass =64%), and the left intraparietal and transverse sulci (all=67%; QC pass=65%) were the regions with the highest proportion of outliers for nfvPPA patients. svPPA patients had the highest proportion of outliers localised in the left superior lateral temporal gyrus (all=89%; QC pass=94%).

When looking at the subcortical regions (Supplementary Fig. 1C, D), the right pallidum had the highest proportion of outliers in PSP (all=48%; QC pass=51%), and the left hippocampus in svPPA (all=57%; QC pass=58%), for both QC groups. The left amygdala also exhibited a high outlier proportion in svPPA, with 58% for QC pass data and 50% when using all data. The left lateral ventricle showed the highest outlier proportion for bvFTD (all=52%; QC pass=50%), CBS (all=36%; QC pass=31%) and nfvPPA patients (all=59%; QC pass=56%).

Qualitative visual review of the segmentation outputs indicated that participants with more severe neuroanatomical atrophy were more likely to fail QC, especially for cortical regions (Supplementary Table 1 and Supplementary Fig. 1). svPPA had the highest QC failure rate for cortical segmentation (Supplementary Table 1), with an average cortical z-score of -1.5 ± 1.41 (mean ± SD) for QC passes, and -2.72 ± 2.57 for QC fails. Similarly, other FTLD groups exhibited lower mean cortical z-scores for QC failures than QC passes (nfvPPA: QC pass=-1.86 ± 1.36, QC fail=-3.38 ± 2.00; bvFTD: QC pass=-1.52 ± 1.7, QC fail=-3.33 ± 2.45; CBS: QC pass=-1.09 ± 1.69, QC fail =-2.13 ± 1.96; PSP: QC pass =-0.6 ± 1.31, QC fail=-2.69 ± 2.2).

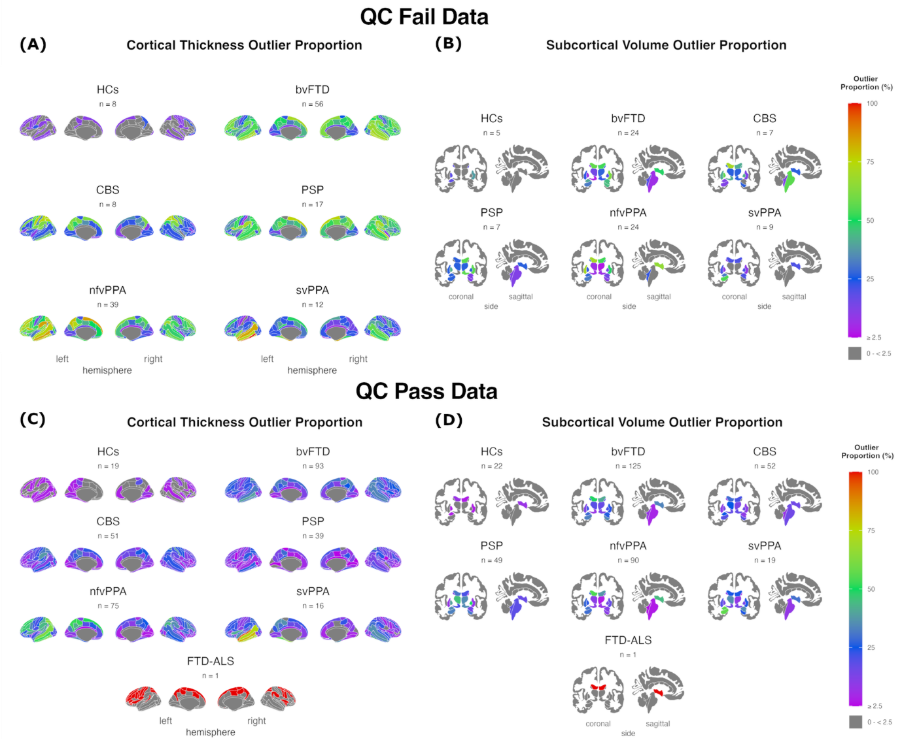

**Supplementary Figure 1 Outlier brain maps using QC fail and pass data:** Brain maps showing percentage of outliers per region for quality control (QC) fail patients (top), including **A)** 150 cortical regions and **B)** 37 subcortical regions, and brain maps for individuals whose segmentations passed QC (bottom), including **C)** 150 cortical regions and **D)** 37 subcortical regions. The colour bar reflects outlier proportions from 2.5% to 100%, and grey represents regions with 0 - <2.5% outliers.

|  | **HCs** | **bvFTD** | **svPPA** | **nfvPPA** | **CBS** | **PSP** |
| --- | --- | --- | --- | --- | --- | --- |
| **Subcortical** | R. putamen (40%) | R. putamen (63%) | L. hippocampus (56%) | L. lateral ventricle, L. putamen (71%) | L. lateral ventricle (71%) | R. lateral ventricle, R. putamen, R. ventral DC (57%) |
| **Cortical** | R. middle frontal gyrus, R. orbital gyrus, R. precuneus gyrus, L. subcentral gyrus and sulci (25%) | L. and R. inferior temporal gyrus (75%) | L. inferior temporal gyrus (100%) | L. superior frontal, L. temporal middle, L. inferior supra marginal parietal gyrus (85%) | R. and L. superior parietal gyrus, R. and L. intraparietal and transverse parietal sulcus, R. postcentral sulcus, L. central sulcus (75%) | L. and R. superior frontal gyrus, R. superior lateral temporal gyrus (76%) |

**Supplementary Table 1 Regions with highest outlier proportions using QC fail data:** Table of the subcortical and cortical regions with the highest outlier proportion measured from segmentations classified as “fail” at quality control across FTLD groups.

|  | **bvFTD** | **svPPA** | **nfvPPA** | **CBS** | **PSP** |
| --- | --- | --- | --- | --- | --- |
| **Semantic Fluency** | β = -0.09, *p* < 0.0001 | β = -0.03, *p* = 0.61 | β = -0.08, *p* = 0.051 | β = -0.19, *p* < 0.0001 | β = -0.07, p = 0.03 |
| **Letter Fluency** | β = -0.08, *p* =0.0009 | β = 0.003, *p* =0.97 | β = -0.12, *p* = 0.0004 | β = -0.1, *p* = 0.007 | β = -0.03, *p* = 0.37 |
| **Rey’s Figure Recall** | β = -0.05, *p* = 0.0001 | β = -0.05, *p* = 0.18 | β= -0.03, p = 0.32 | β = -0.10, *p* = 0.0001 | β = -0.05, *p* = 0.015 |
| **Rey’s Figure Copy** | β = -0.06, *p* = 0.003 | β = -0.08, *p* = 0.11 | β = -0.13, *p* = 0.0028 | β = -0.20, *p* < 0.0001 | β = -0.08, *p* = 0.01 |
| **FBI-A** | β = 0.05, *p* = 0.0014 | β = -0.02, *p* = 0.45 | β = 0.08, *p* = 0.0002 | β = 0.04, *p* = 0.09 | β = -0.01, *p* = 0.62 |
| **FBI-AB** | β = 0.05, *p* = 0.03 | β = -0.05, *p* = 0.27 | β = 0.09, *p* = 0.0006 | β = 0.05, *p* = 0.07 | β = -0.03, *p* = 0.44 |

**Supplementary Table 2 Association between cognitive performance total outlier count**: Correlations between total outlier count (tOC) and cognitive performance in the FTLD groups. Age- and sex-adjusted linear regression was used between tOC and Frontal Behavioural Inventory (FBI) A FBI-AB, and linear regression adjusted for age, sex and years of education was used for tOC between semantic fluency, letter fluency, Rey’s figure recall and copy.

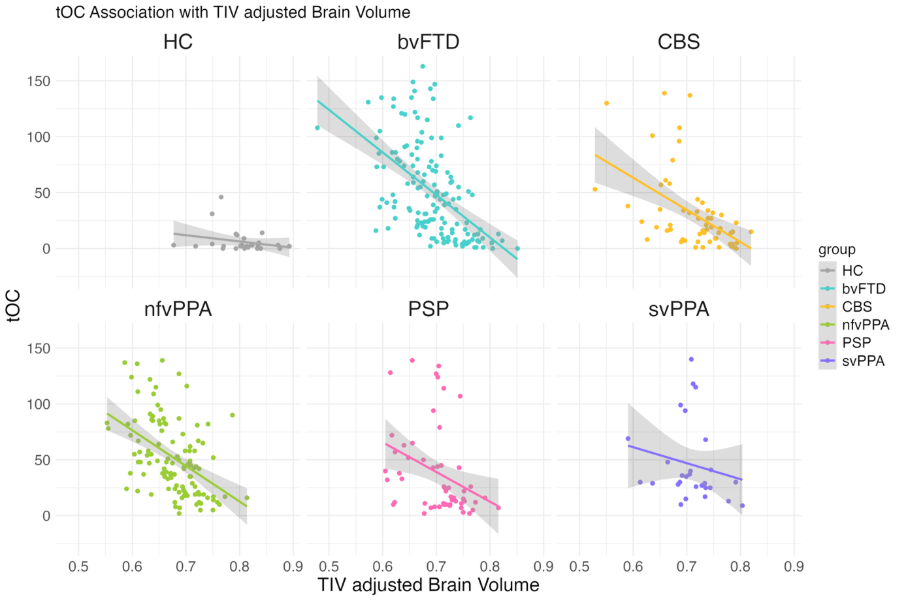

**Supplementary Figure 2 Association between total outlier count and brain volume**: Associations between brain volume derived from SPM (and adjusted for TIV) and the total outlier count (tOC) in each diagnostic group from the linear regression model.

|  | **bvFTD** | | **svPPA** | | **nfvPPA** | | **CBS** | | **PSP** | |
| --- | --- | --- | --- | --- | --- | --- | --- | --- | --- | --- |
| **Disease Severity** | **CDR^®^+NACC FTLD** ≤ **0.5** | **CDR^®^+NACC FTLD** ≥ **1** | **CDR^®^+NACC FTLD** ≤ **0.5** | **CDR^®^+NACC FTLD** ≥ **1** | **CDR^®^+NACC FTLD** ≤ **0.5** | **CDR^®^+NACC FTLD** ≥ **1** | **CDR^®^+NACC FTLD** ≤ **0.5** | **CDR^®^+NACC FTLD** ≥ **1** | **CDR^®^+NACC FTLD** ≤ **0.5** | **CDR^®^+NACC FTLD** ≥ **1** |
| **Mean tOC (± SD)** | 40.2 ± 37.7 | 60.2 ± 44.2 | 39.8 ± 25.1 | 47.2 ± 38.6 | 39.2 ± 29.6 | 62.8 ± 36 | 24.6 ± 29.8 | 61.2 ± 42 | 25.0 ± 22.7 | 68.3 ± 53 |
| **Median Hamming distance (IQR)** | 41 (24) | 66 (19.5) | 37.75 (13) | 37.25 (25.25) | 44 (15) | 64.75 (14.25) | 28 (15.5) | 62 (15) | 25 (20) | 67.5 (41.25) |
| **Subcortical** | R. putamen (38%) | L. lateral ventricle (61%) | L. amygdala (63%) | L. hippocampus (67%) | L. lateral ventricle (62%) | L. lateral ventricle (60%) | L. lateral ventricle (26%) | L. lateral ventricle (69%) | L. pallidum (46%) | L. thalamus (69%) |
| **Cortical** | R. superior parietal gyrus (44%) | L. inferior temporal gyrus (62%) | L. superior lateral temporal gyrus (100%) | L. inferior temporal sulcus and gyrus, L. lateral superior temporal gyrus (89%) | L. inferior temporal gyrus (66%) | L. inferior temporal and superior frontal gyrus, L. superior temporal and intraparietal and transverse parietal sulci (73%) | R. postcentral gyrus, L. inferior supramarginal parietal gyrus (all 40%) | R. superior parietal gyrus (77%) | R. superior parietal gyrus (50%) | L. Opercular part of the inferior frontal gyrus, L. Marginal branch of the cingulate sulcus (69%) |

**Supplementary Table 3 Outlier and Hamming distance stratified by CDR^®^+NACC FTLD Global score**: Mean total outlier count (tOC) (± standard deviation, SD), median Hamming distance (interquartile range, IQR), and the subcortical and cortical regions with the highest outlier proportion for mild (CDR^®^+NACC FTLD Global score ≤ 0.5) and severe (CDR^®^+NACC FTLD Global≥ 1) disease severity cases across FTLD groups.

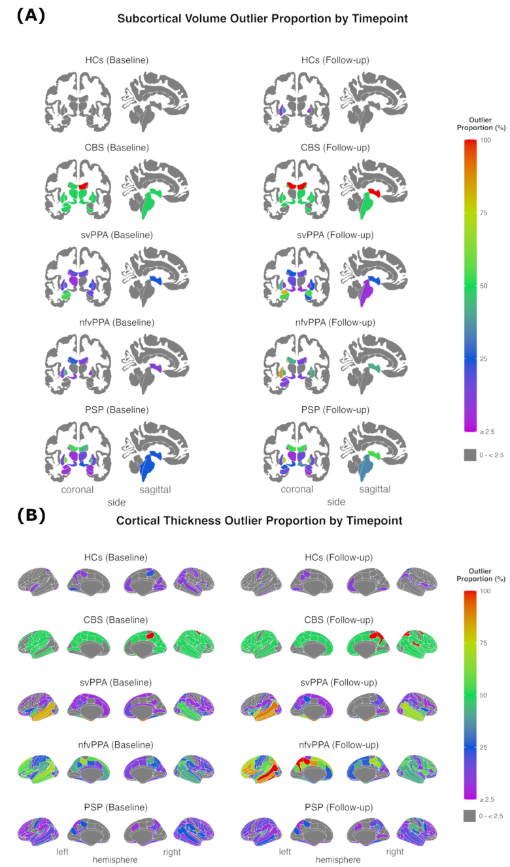

**Supplementary Figure 3 Outlier brain maps across timepoints:** Brain maps showing the outlier proportions, stratified by timepoint, across groups and spatially mapped onto **A)** 37 subcortical regions illustrating their volumes and **B)** 150 cortical regions representing their thickness. The colour bar represents outlier proportions from 2.5% to 100%, and grey indicates regions with 0 - <2.5% outliers.

|  | **HC**  **(*n*=8)** | | **svPPA**  **(*n*=11)** | | **nfvPPA**  **(*n*=7)** | | **CBS**  **(*n*=2)** | | **PSP**  **(*n*=11)** | |
| --- | --- | --- | --- | --- | --- | --- | --- | --- | --- | --- |
| **Timepoint** | **Baseline** | **Follow-up** | **Baseline** | **Follow-up** | **Baseline** | **Follow-up** | **Baseline** | **Follow-up** | **Baseline** | **Follow-up** |
| **Median Hamming distance (IQR)** | 4 (3.12) | 6.5 (2.75) | 24 (8.5) | 34 (10.5) | 43 (25) | 40 (29.5) | 51.5 (0) | 58 (0) | 20 (19) | 26 (13) |
| **Subcortical** | - | L. pallidum (38%) | L. hippocampus (55%) | L. amygdala (82%) | L. pallidum (43%) | L.putamen (86%) | R. lateral ventricle (100%) | R. and L. lateral ventricle, 3^rd^ ventricle (100%) | L. pallidum (64%) | L. pallidum (73%) |
| **Cortical** | L. lingual gyrus, L. lingual part of the medial occipito-temporal gyrus, R. horizontal ramus of the anterior segment of the lateral fissure, R. marginal part of the cingulate sulcus (25%) | R. superior occipital gyrus (38%) | L. and R. parahippocampal part of the medial occipito-temporal gyrus, L. temporal pole, L. temporal plane of the superior temporal gyrus, L. inferior temporal gyrus, L. superior lateral temporal gyrus (91%) | L. and R. temporal plane of the superior temporal gyrus (100%) | L. superior frontal and superior temporal sulcus, L. lateral occipito-temporal sulcus, L. marginal part of the cingulate sulcus, L. inferior angular parietal gyrus, L. inferior orbital frontal gyrus, L. transverse frontopolar gyri and sulci (71%) | L. precuneus gyrus, L. inferior and superior temporal sulcus, L. marginal part of the cingulate sulcus (100%) | R.marginal part of the cingulate sulcus, R. superior part of precentral sulcus (100%) | R. marginal part of the cingulate sulcus, R. superior part of precentral sulcus, R. superior parietal gyrus, R. precuneus gyrus, R. posterior segment of the lateral fissure, R. intraparietal and transverse parietal sulcus (100%) | R.superior parietal gyrus (46%) | R. superior parietal gyrus (55%) |
| **Regions with increasing outlier proportions** | 17 | | 73 | | 99 | | 41 | | 51 | |
| **Regions with stable outlier proportions** | 145 | | 79 | | 77 | | 127 | | 98 | |
| **Regions with decreasing outlier proportions** | 20 | | 30 | | 6 | | 14 | | 33 | |

**Supplementary Table 4 Highest outlier regions and Hamming distance by timepoint**: Median Hamming distance (interquartile range, IQR), subcortical and cortical regions with the highest outlier proportion at baseline and follow-up, along with number of regions across FTLD groups showing an increase or decrease in outlier proportions or remained stable between timepoints.
